# Predefined Personalized Clinical Trial Response Thresholds Exploiting Synthetic Controls

**DOI:** 10.64898/2026.12.01.26369429

**Authors:** Nicholas J. Schork, Laura H. Goetz

## Abstract

We consider strategies for determining effect sizes to define the success of clinical trials that are rooted in an intervention’s ability to induce predefined ‘target health states’ (THS) among the participants. Despite the broad applicability of the method, we argue that THS-based methodologies have unique advantages for trials investigating candidate geroprotectors given interests in their potential to ‘reverse’ or slow the aging rate. Different metrics and data types for determining THSs may be exploited (e.g., performance on a memory test, intrinsic capacity score, reversal of a biological clock).

THS-based designs focus on the probability of achieving the target health state purely by chance, or without the aid of the intervention of interest, estimated in advance of the trial by exploiting ancillary population data and synthetic control techniques. In this context the derivation of THS can provide insight into counterfactual scenarios at the heart of causal inference. By focusing on responses (i.e., meeting the THS criteria) or non-responses (i.e., not meeting the THS criteria) among the trial participants, two levels of improbability guide the statistical significance of the success of THS-informed trials: the prior probabilities that individuals achieve their THSs and the number of responders in the trial, possibly relative to controls. As motivation, we describe the use of THS in the ongoing multimillion dollar XPRIZE Healthspan competition. We also discuss the mechanics behind determining the target THSs from population data using mixed model techniques and extensions, as well different settings and contexts where they may be exploited. Finally, we consider their limitations, important extensions, and areas for future research.

## INTRODUCTION

The criteria for determining the success of a clinical trial are usually set well in advance of the execution of the trial. These criteria are often based on a target ‘effect size’ that the intervention in question should exhibit and are typically population-based; for example, lowering the average blood pressure of trial participants receiving the intervention by a specified amount relative to participants receiving a placebo. Such criteria certainly speak to the effects of an intervention in the population, as well as validation of its mechanism-of-action (MOA) on phenotypes of interest, but largely ignore individual responses as well as the clinical meaningfulness of those individual responses.(1-3) In addition, changes to a protocol after it is initiated to accommodate phenotypic or overall design problems can raise questions about the reliability of the inferences drawn from the results.(4) Post-hoc or secondary analyses meant to identify, e.g., unequivocal responders or heterogeneous intervention effects are often pursued, and, while clearly no substitute for clearly defined outcomes guiding the trial, could motivate better indications of the ultimate clinical utility of an intervention.(5, 6) This is particularly true for trials meant to evaluate the effects of emerging geroprotectors that are designed to reverse or slow the aging rate and enhance healthspan and lifespan as a result, as there is ongoing debate about the clinical and public health meaningfulness of endpoints that could be used in such trials.(7-9)

We consider clinical trials designs that focus on an intervention’s ability to induce predefined ‘target health states’ (THS) for the participants in the trial based on either knowledge of those participants’ current poor heath metrics, their unhealthy trajectories over a period of time, or the health profiles or trajectories of individuals that are similar to them based on some criteria. The important element in these trials is that the probability of achieving the THS purely by chance or without the aid of an intervention could be estimated prior to the execution of the trials. A resulting trial then focuses on counts of responses (i.e., meeting the predefined THS criteria) and non-responses (i.e., not meeting the predefined THS criteria) among the participants. If a control (e.g., placebo) arm of the trial is adopted, the trial results can be summarized and assessed in a simple 2 x 2 table with response on one axis and trial arm on the other. Inferences about the efficacy of the intervention can then be pursued through standard contingency table analysis methods. As such, two levels of improbability guide inferences about the success of the trial if more than one participant is involved: the prior probabilities of response and the frequency of responders possible relative to a control group.

Trials that exploit predefined criteria for individual response are not unprecedented. Table 1 provides a list of published clinical trials that made use of *a priori* defined response criteria (i.e., THSs) but did not take advantage of the methodology described here. Another good example of a trial exploiting THS is the XPRIZE healthspan competition focused on the efficacy of candidate geroprotectors which is discussed in more detail later. The THS exploited in the trials at the heart of the competition are to reflect personalized ‘age reversals’ defined by individuals achieving values on health metrics consistent with someone 5, 10 or 20 twenty years younger with similar baseline characteristics (e.g., sex, ancestry, covariate profile, etc.).(10, 11) Figure 1 provides a simple graphical representation of the age-reversal phenomenon using VO2 peak respiratory volume as a health metric.(12)

**Table 1.** Published studies describing the design, execution and results of clinical trials that have exploited a priori defined intervention response criteria.

| **Condition/Trial** | **Drug/Dose** | **Year** | **Responder Definition (timepoint)** | **ActiveN** | **Active Responders** | **Control N** | **Control Responders** | **PMed ID** |
|---|---|---|---|---|---|---|---|---|
| Hypertension (HOT) | Felodipine-based | 1998 | DBP ≤90 / ≤85 / ≤80 mmHg (end of study) | 2623 | 57%-84% | - | — | 11158211 (23) |
| Rheumatoid Arthritis | Anakinra + MTX | 2002 | ACR50 at month 6 | 250 | 23% | 251 | 10% | 12428223 (24) |
| Hypertension (ALLHAT) | Multiple Medications | 2002 | BP control <140/90 mmHg (year 4) | 15,255 | 61.2%-68.2% | - | — | 12678218 (25) |
| LDL Cholesterol (STELLAR) | Rosuvastatin vs others | 2003 | LDL-C <100 mg/dL (wk 6) | 156 | 53–80% | - | 8-70% | 14687438 (26) |
| Ulcerative Colitis (ACT-1) | Infliximab 5 mg/kg | 2005 | Mayo clinical response (↓≥3 & ≥30% + rectal bleeding ↓≥1, wk 8) | 121 | 69% | 121 | 37% | 16339095 (27) |
| Smoking Cessation | Varenicline vs placebo | 2011 | CO-confirmed continuous abstinence (CAR) weeks 9–12 | 250 | 42.30% | 254 | 8.80% | 20864613 (28) |
| Psoriasis (ERASURE) | Secukinumab 150 mg | 2014 | PASI 75 at week 12 | 245 | 71% | 248 | 4% | 25007392 (29) |
| Psoriasis (FIXTURE) | Secukinumab 300 mg | 2014 | PASI 75 at week 12 | 327 | 76% | 326 | 5% | 25007392 (29) |
| LDL Cholesterol (ODYSSEY) | Alirocumab + statin | 2015 | Goal attainment: LDL-C <70 mg/dL (wk 24) | 1553 | 81% | 788 | 9% | 25773378 (30) |
| Migraine (STRIVE) | Erenumab 70/140 mg | 2017 | ≥50% reduction in monthly migraine days (months 4–6) | 317 | 43.3%-50.0% | 319 | 26.60% | 29171821 (31) |
| Obesity (STEP-1) | Semaglutide 2.4 mg | 2021 | ≥5% weight-loss from baseline (wk 68) | 1306 | 86.40% | 655 | 31.50% | 33567185 (32) |

**Figure 1.**
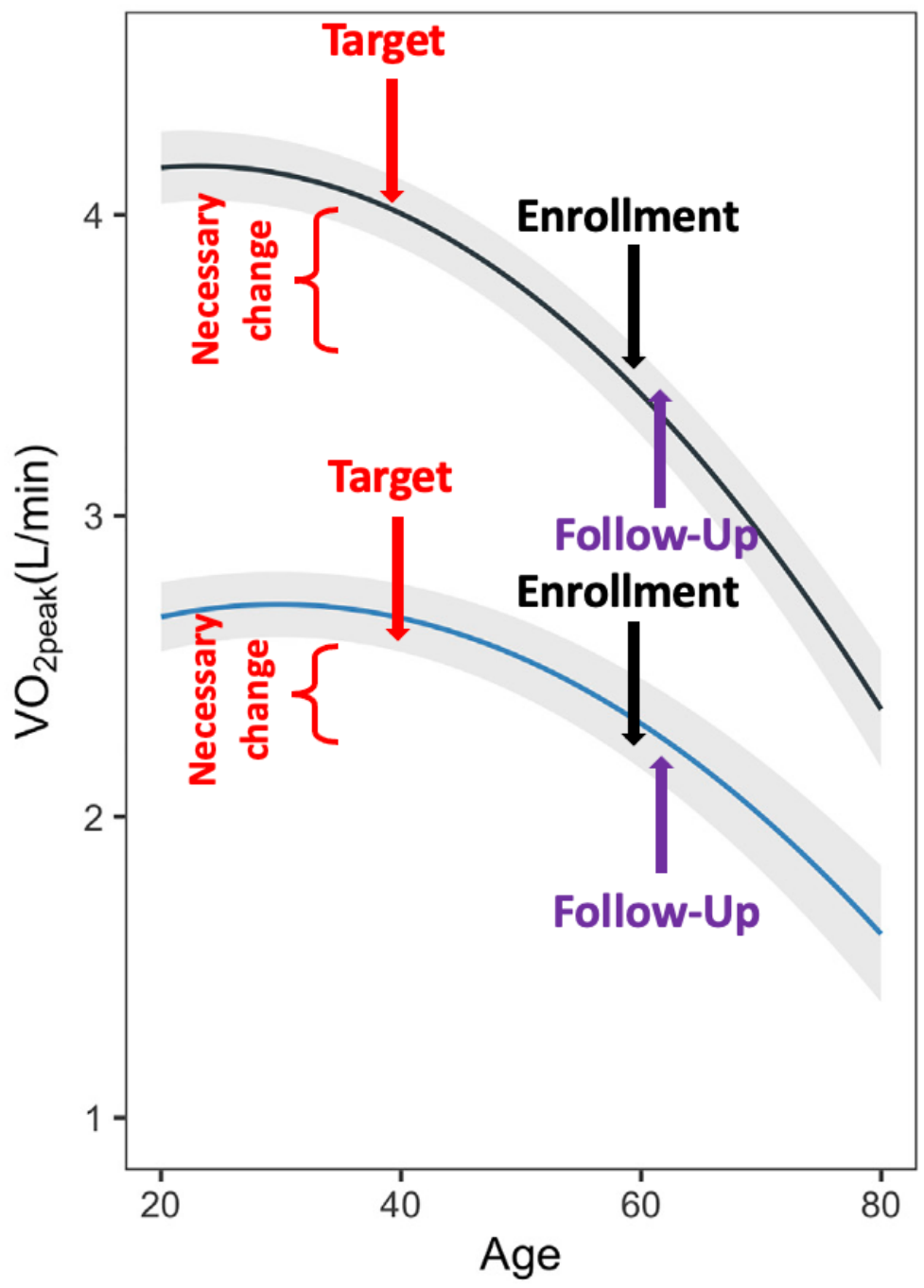
Graphical representation of the choice of values to define personal THS values for declaring response using epidemiologic data on VO2 peak respiratory volume as an example. Average male VO2 peak age trajectories follow the black line; females follow the blue line. Gray shaded areas result 95% confidence bands. A hypothetical male and female have values at enrollment indicated by the red lines at age 60. Based on their covariate profiles, VO2 peak values consistent with where they would have been 20 years earlier for this individual at age 40 are indicated in red at the target age 40. Their post-intervention follow-up values that would be expected without an intervention are denoted in purple. The difference in the enrollment and target values is the necessary change needed to be observed for them to be considered responders. Adapted from(12) .

Ultimately, by focusing on *a priori* defined criteria for response to an intervention one can ensure that the clinical response meets the standard of clinical meaningfulness and hence produces a signal that rises above the noise for any individual trial participant. Ideally one would have historical data on each trial participant to help ground or define appropriate responses (Schork, manuscript in preparation), but that may be impossible. Instead, a control group could help characterize and quantify the natural age-related time course of a phenotype in the absence of an intervention and help determine, probabilistically, the chance any target individual is likely to exhibit a clinically meaningful response that deviates from what is expected in the absence of an intervention. Thus, the control group analyses would provide counterfactual values for those receiving the intervention. This is consistent with the growing literature on digital twins and synthetic controls,(13-15) as well as the use of natural history studies to contextualize responses in clinical trials focusing on rare diseases and N-of-1 trial settings.(16-19)

In the Methods section below, we first provide a description of the use of THS in the design of the XPRIZE Healthspan competition to motivate our proposed models and simulation studies. Following this, we focus on the proposed basic linear mixed model for characterizing variation in health metrics using a control data set that can contextualize the response exhibited by a target individual in a trial. We then consider extensions to situations involving non-linear trajectories, followed by a discussion of settings for which THS reflecting some degree of age-reversal are of interest. These models consider the computation of probabilities that a target individual – easily expanded to a set of individuals – reaches a value of a phenotype or THS outcome at a follow up time after receiving an intervention. We assume that a phenotype or outcome variable naturally declines with age, but the methodology can easily accommodate those which increase with age. We then provide results of simulation studies showcasing the methodology in a separate section. We end with some thoughts on the overall strategy and analysis techniques, their limitations and extensions, and areas for future research.

## METHODS FOR DEFINING RESPONSE

### The XPRIZE Healthspan Trial Design

The basic design of the XPRIZE Healthspan competition clinical trials motivated the framework described in sections 1-3 above and will ultimately exploit THS constructs.(10, 11) The competition will reward a cash prize to a group – or groups – that can demonstrate that a candidate geroprotective intervention can ‘reverse’ the natural deleterious trajectories of health metrics in three domains associated with aging: cognitive decline, immune system degradation, and compromised muscle function by 5, 10 or 20 years after a one-year intervention period. Each of the competing groups will execute a trial to determine if individuals in an active arm of a trial have a better response rate (i.e., hit the age-reversal based THS) than those in a control arm. The proposed target age-reversal criteria to be used in the competition define a THS of the type discussed here. Different data sets are being analyzed to identify synthetic controls and create the THS for each of the 3 domains of interest using very specific health metrics for each.(10, 11) We tailor our simulation studies described in the next section to settings with the XPRIZE competition specifications and expectations.

### 1. The Basic Linear Model

#### 1.1. Overview

We develop the overarching strategy for assessing the statistical significance of a clinical trial participant’s change in a trial endpoint or health metric relative to what is expected based on a control data set. We showcase this assuming the endpoint or health metric of interest naturally declines with age, but the methodology can be easily extended to settings where an increase is expected. We then show how the methodology can be used to define very specific THS values for that metric. We assume that data from a longitudinal study are available for which some number of participants in the study were not actively involved in testing a new intervention. The participants in this study provide important control data and may have many visits per participant as well as measurements taken at irregular and participant-specific time points over a time period that possibly goes beyond the time period associated with a clinical trial of interest. We also assume that a target individual participating in the clinical trial of interest is measured for a particular phenotype at baseline and again after some period of time, Δ*t*. The primary question is whether that target individual’s observed phenotypic change is unusual and ultimately significantly different in a statistical sense from changes observed in the control group that likely reflect, e.g., the natural aging process.

The strategy has three steps. First, a mixed-effects model is fit to the longitudinal control cohort data, decomposing variability in a potential trial endpoint or health metric into a fixed mean trajectory over time, between-subject random intercepts and slopes, and within-subject residual noise. Second, we leverage the fitted variance components to reconstruct the distribution of changes over the gap Δ*t* exhibited by the controls (note: the exact Δ*t* does need to occur in the control data set). Third, we probabilistically assess the observed change exhibited by a target individual participating in the trial relative to the distribution of changes or trajectories from the analysis of the data from the cohort of controls.

For control individual *i* at visit *j*, let *y*_*ij*_ denote a measured value at their age at visit or measurement time *t*_*ij*_ (in, e.g., years). The *y*_*ij*_ measurement values from each control individual can be modeled using a basic linear mixed model:

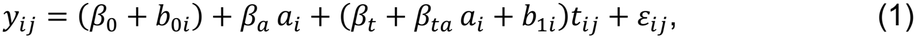

where *a*_*i*_ is age of subject *i* at their initial or baseline visit centered at a reference age (e.g., 45 years); *β*_0_ is the population intercept at *t* = 0 and reference age; *β*_*t*_ is population rate of decline per year (here we assume a decline is associated with aging, but increases can be easily modeled as well); *β*_*a*_ is the effect of baseline age of the value of the outcome phenotype; *β*_*ta*_ is the effect of the baseline age on the rate of decline (i.e., an age at baseline x time interaction); *b*_0*i*_ is subject *i*’s random deviation from their model-predicted phenotypic outcome value; and *b*_1*i*_ is subject *i*’s random deviation in slope. Covariates can be easily incorporated into the model by adding appropriate coefficient terms and associated variables.

To model variation in the individual y-intercept and slope terms, we consider an appropriate covariance matrix, ***G***, for the y-intercept and slope random effects (*b*_0*i*_, *b*_1*i*_):

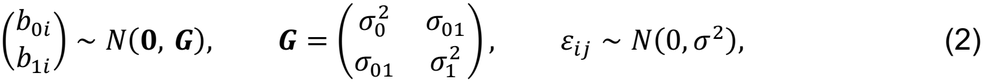

where 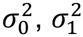 and *σ*_01_ are the variance of the individual y-intercepts, the variance of the individual slopes, and the covariance between the y-intercepts and the slopes, respectively; *σ*^2^ is the within-person residual (i.e., measurement error) variance. We assume all random effects and residuals are mutually independent.

Several features of this model deserve emphasis. First, the effect of an individual’s age on the health metric of interest is modeled in part as an interaction with time. Thus, the coefficient *β*_*ta*_ allows, e.g., older individuals to decline faster. Because age is centered at the population mean, *β*_0_ remains interpretable as the mean baseline value for an individual of average age. The main effect *β*_*a*_ shifts the mean only and as shown later, has no effect in quantifying the change for a target individual. Rather it is retained in the model because omitting it would require accommodating differences in the average or baseline values by age into the residual and inflate *σ*^2^. Second, time is measured from each participant’s own baseline or initial time entering the study. Thus, visit times need not be common across subjects, and the number of visits may differ. Third, the key variance components are distinguished throughout: ***G*** describes how individuals differ from one another and *σ*^2^ describes how measurements on the same individual differ. Only *σ*^2^ can be estimated more reliably by collecting more measures on a target individual and the effect can be quantified in a wide variety of settings (Schork, manuscript in preparation), and *G* captures inter-individual variability which is key for contextualizing any target individual’s trajectory or response.

### 1.2. Assessing change for a target individual

Consider the change from baseline for a target individual to a new time point of length Δ*t* from the baseline time point (referred to as time 0) with the age of the target individual recorded at that time. The individual’s age at time 0 will be used to evaluate changes in the health metric at a later time:

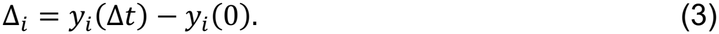

Writing both timepoints into Equation 1 and subtracting them, the random intercept *b*_0*i*_ appears identically in both terms and cancels, as do *β*_0_ and the age main effect *β*_*a*_*a*_*i*_. The resulting equation is:

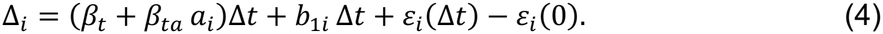

This equation shows that a within-person difference between two timepoints can alleviate some of the population level variability confounding inferences about any one individual’s changes over time. This makes sense since an individual with elevated values of the health metric relative to others does not really affect how much they change over time, so 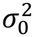 and *σ*_01_ do factor into this change. Taking the expectation and variance of Equation 4 gives the two quantities that define the distribution of control values and trajectories:

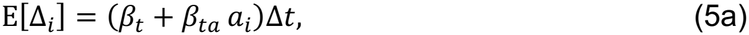

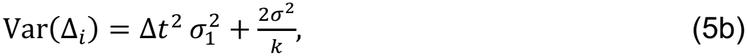

where *k* is the number of measurements made on a target individual at baseline and the follow-up time point (often *k*=1). Equation 5b provides a generalization of a standard error of a change from baseline to an arbitrary, individual-specific change exhibited at a follow-up time. Two phenomena are reflected in equation 5b, however. First, the factor Δ*t*^2^ suggests that change becomes more variable across individuals the longer the gap between the baseline and a target timepoint, which is intuitive. Second, the variation at a change value evaluated at one time gap does not generalize to another which is also intuitive if the normal trajectory or decline is non-linear or known to be more variable around a certain age (e.g., menopause). The term 2*σ*^2^*/k* reflects the two independent measurement occasions, one at the initial assessment time point, *y*_*i*_(0), and one at the end of the trial to assess change, *y*_*i*_(Δ*t*), and shrinks toward zero as *k* replicate readings are averaged. The use of multiple measurements provides a very intuitive and reasonable way to reduce the error when *σ*^2^ is large.

### 1.3. Standard errors associated with a change

There are three standard errors that can be estimated from equations 1-5, but they are very different in what they measure and hence should be used only in appropriate inferential settings. The first is the individual-referenced standard deviation and is derived as the square root of Equation 5b:

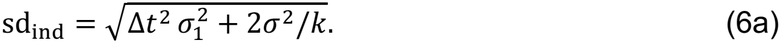

This standard deviation captures the spread of change among individuals such as a target individual. It is the correct estimate to use in formulating test statistics seeking to determine whether one individual’s change is anomalous, and it does not shrink as the control sample grows. The second is the standard error of the estimated mean change:

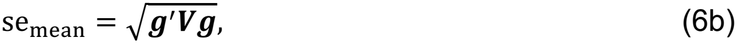

where ***V*** is the covariance matrix of the fixed-effect estimates and ***g*** is the gradient of the expected change in Equation 5a with respect to ***β*** — the vector with entry Δ*t* in the position of *β*_*t*_, entry *a*_*i*_Δ*t* in the position of *β*_*ta*_, and zero elsewhere. This standard error can be used to test different sorts of hypotheses than the other two: whether the population mean change differs from some value. It shrinks toward zero as the control sample grows, and using it to detect differences between individuals would identify nearly everyone as anomalous in a large control study. The third is the predictive standard deviation and combines sources of uncertainty reflected in the other two error estimates:

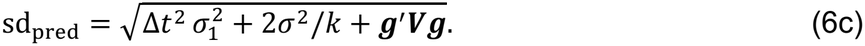

Equation 6c provides the standard deviation of the difference between a target individual’s change and its estimated expected value given normal trajectory (e.g., based on the control data) and is the appropriate quantity to be used for our purposes. When the control sample is large, sd_pred_ ≈ sd_ind_ but when it is small, the second term, ***g*^’^*Vg***, protects against misleading claims of the significance of a change.

### 1.4. The test and the reference interval

For a target individual with centered age *a*_*i*_, time gap until a follow-up measurement Δ*t*, baseline value *y*_*i*_(0) and observed follow-up value *y*_*i*_(Δ*t*), define the observed change 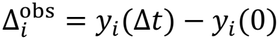 The test statistic is:

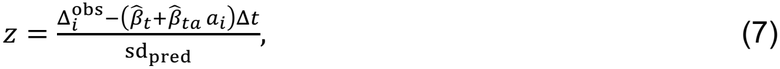

and is to be referred to a standard normal distribution for a two-sided p-value, and a prespecified 95% confidence interval for a ‘normal’ or expected change is:

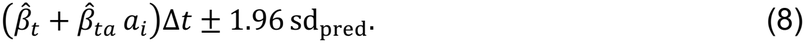

### 1.5. The response threshold

For a trial leveraging the probabilistic assessment of a target individual’s change, the upper endpoint of Equation 8 provides an intuitive predefined response threshold with the probability of that response or the change over time in a value, and

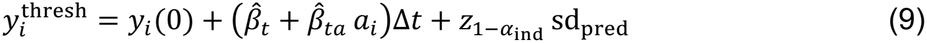

provides the same threshold but gives that actual value on a measurement scale that defines the threshold, where *α*_ind_ is the one-sided exceedance probability the trial is willing to accept for a single target individual. This threshold is computable using a target individual’s baseline value before they are followed up and it is specific to that individual’s age and gap. Under the null hypothesis that an individual’s change is consistent with natural aging and not an intervention effect, it is exceeded with probability *α*_ind_. The z-based p-value in equation 9 assumes normality of the random effects and residuals but with a small control sample, a *t* reference distribution with Satterthwaite degrees of freedom is preferable.(20) As noted, the factor of two with *k=1* in Equation 5b assumes single measurements at each endpoint and averaging *k* replicates replaces it by 2*/k*. If residuals are serially correlated — which is plausible when visits are closely spaced in time — a continuous-time autoregressive structure (corCAR1; (21)) could be added, in which case the two residual terms contribute 2*σ*^2^(1 − *ρ*(Δ*t*)) rather than 2*σ*^2^, where *ρ*(·) is the residual correlation function. Note that this *reduces* the change variance at short gaps. No multiple comparisons adjustment is applied across individuals or measures in this context, but one should be applied if assessing many target individuals’ responses.

## 2. Non-linear trajectories

### 2.1. Basic polynomial model

This section extends the linear model framework described in the previous section to a polynomial trajectory of degree *P*, retaining the same overall approach and assumptions (e.g., the random intercept cancels when computing a within-person difference), but now modeling the gap or change in the health metric of interest between time points implicates every power up to *P*. For control individual *i* at visit *j*,

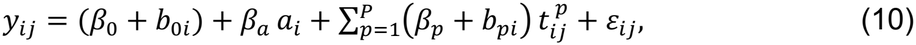

where:

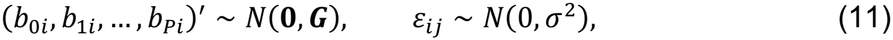

and *G* is now a (*P* + 1) × (*P* + 1) matrix. Each polynomial term, *p* = 1, …, *P*, comes with a fixed coefficient, *β*_*p*_, reflecting the population-average trend for the power of the polynomial, and an individual-specific random coefficient, *b*_*pi*_, reflecting that individual’s departure from this trend. Note that covariate-by-time interactions may modify any of the polynomial terms as in Section 1. A quadratic model (*P* = 2) captures a single acceleration or deceleration and a cubic term (*P* = 3) additionally could capture a potential inflection point.

### 2.2. The generalized change variance

Consider again a within-individual change from baseline: (*t* = 0) to *t* = Δ*t*. Every polynomial term in Equation 10 vanishes at *t* = 0, and the random intercept appears identically at both endpoints, so it cancels as before. To facilitate the modeling for the change, we can collect the powers of the gap into the vector:

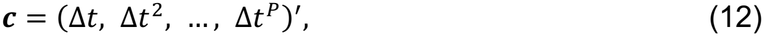

and let ***S*** be the *P* × *P* sub-block of ***G*** holding only the random slope and curvature coefficients (*b*_1*i*_, …, *b*_*Pi*_) because the intercept row and column of ***G*** are non-consequential given that the intercept cancels. Then the individual change is ***c***^’^(*b*_1*i*_, …, *b*_*Pi*_)^’^ plus two independent residuals, and:

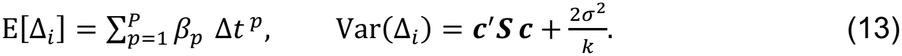

Equation 13 is a matrix generalization of the scalar quantities in Equation 6a. Setting *P* = 1 recovers equation 6a since then ***c*** = Δ*t* and 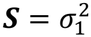 . The practical implication of modeling a non-linear change is that a linear approximation misstates the change variance whenever the trajectory is curved. However, the direction of the error depends on the size of the gap between the baseline and follow-up timepoints: for a short gap a linear fit absorbs curvature into the random slope and residual and can overestimate the variation in changes over time.

### 2.3. The test statistic and reference interval

The test statistic and accompanying confidence intervals needed to assess the significance of a change relative to control data are formed exactly as in Section 1 for the linear model:

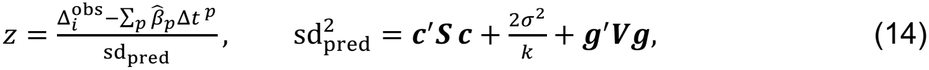

with ***g*** now being the gradient of ∑_*p*_ *β*_*p*_ Δ*t* ^*p*^ with respect to the fixed coefficients; that is, the vector containing Δ*t* ^*p*^ in the position of each *β*_*p*_. There are a few notable facts about this formulation of a non-linear model. First, the derivative of the fitted trajectory, ∑_*p*_ *p β*_*p*_ *t*^*p*−1^, gives the local rate of decline at any time, and is useful for reporting how fast an individual is declining at their current age, which is something a single linear slope cannot express. Second, the raw powers *t, t*^2^, *t*^3^ are strongly collinear and can make ***G*** difficult to estimate. Rescaling time to a unit range (for example, decades) or using orthogonal polynomials could improve conditioning without changing the fitted trajectory. Third, without knowing *a priori* the appropriate degree of curvature for healthy metric values as a function of age, one could use the lowest degree that captures the curvature, comparing nested models by likelihood-ratio tests or information criteria and inspecting residuals for systematic curvature. Also, the random-effect structure deserves at least as much care in choice as the fixed components, since the parameters governing the random-effects determine the threshold. Fourth, if the decline of a health metric of interest as a function of age is sharply non-polynomial, then other functions should be used, since extrapolating values from polynomials is not reliable.

## 3. Defining a THS via age reversal

### 3.1. Basic modeling extensions

Sections 1 and 2 describe models and analysis methods to determine whether a target individual’s change is unusual; i.e., significantly different at some probabilistic level from what is expected. This section uses the control population’s age-related decline to ‘back-predict’ the value a target individual most plausibly held some years earlier. The proposed model treats attainment of an earlier and, for a declining measure, higher value during an intervention, as reflecting an age reversal-based THS, ultimately allowing computations reflecting how improbable reaching that THS value would be under natural aging processes alone. The derivation of the age-reversal-based THS has three properties that make it attractive as a trial endpoint. First, the reversal amount *r* is continuous: any number of years may be specified, not only, e.g., 5, 10, or 20. Second, the threshold is individual-specific, because it is anchored on that person’s own baseline record rather than on a population norm and could include covariate information. Third, the THS result is reportable on a scale clinicians and participants can easily understand: years of aging reversed, rather than in units of a test score.

### 3.2. The mixed model on chronological age

Because age reversal is defined relative to the aging trajectory estimated from the control data, the control data must be fit on chronological age as the time scale rather than the length of time an individual was in a study or the timing of its initial and follow up data collections. For control subject *i* at visit *j*, we consider the following model:

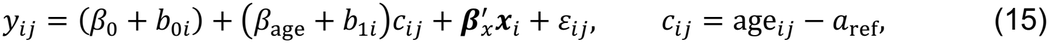

Where age_*ij*_ is the chronological age of control subject *i* and visit *j*; *β*_age_ is the population rate of decline per year of age; ***β***_*x*_ are coefficients for effects of baseline covariates *x*_*i*_; (*b*_0*i*_, *b*_1*i*_)^’^ ∼ *N*(**0, *G***); *ε*_*i*j_ ∼ *N*(0, *σ*^2^); and a_ref_ is a reference age. Irregular spacing and unequal visit counts do not pose any problems, since age is simply a continuous covariate.

### 3.3. Back-prediction to an arbitrary earlier age

Let the target individual contribute *m* ≥ 1 pre-intervention or baseline data points at collected visits at centered ages ***c***_*b*_ = (*c*_*b*1_, …, *c*_*bm*_)^’^ with observed values *y*_*b*_. Define the baseline design matrices:

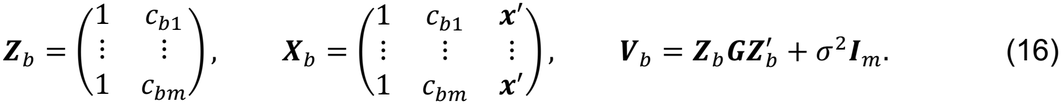

For a prediction age *a*^’^ with centered value *c*^’^ = *a*^’^ – *a*_ref_, let ***z***_*a*_ = (1, *c*^’^)^’^ and ***x***_*a*_ = (1, *c*^’^, ***x***^’^)^’^. Conditioning on the baseline record using best linear unbiased predictions gives:

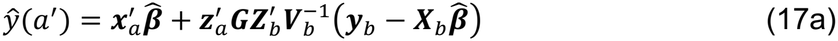

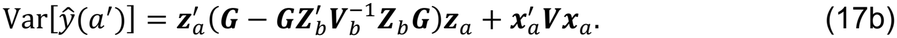

The bracketed matrix 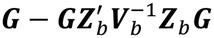 is the posterior covariance of the individual’s random effects given their baseline record. Equation 17a reduces to the elementary conditional-normal formula when *m* = 1, and uses all observations when several pre-intervention visits exist. Note that additional baseline measurements increase the reliability of an individual’s slope and prediction’s based on this slope. Because *ŷ*(*a*^’^) conditions on noisy baseline values, it does not pass exactly through them: it shrinks the individual’s apparent y-intercept and slope toward the population values by an amount determined by the ratio of *σ*^2^ to the between-person variances. This is appropriate since in this formulation an estimate of a simple baseline health metric values minus, e.g., one year of decline in that health metric is improved by accommodating variation within and between individuals but does require a reliable estimate of *σ*^2^ from the control data.

### 3.4. The age-reversal THS and its probability

For a target age-reversal amount in *r* years, computing the appropriate target value requires back-prediction evaluated *r* years before the most recent baseline age *a*_*b*_:

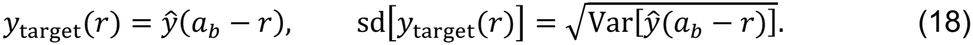

Because the phenotype *y* is assumed to decline naturally with age, *y*_target_(*r*) increases with *r*: it is the value the person most plausibly exhibited *r* years younger, reported with its own predictive standard deviation. This is the predefined response threshold defining the THS for the age-reversal design and can be computed entirely from pre-intervention control data.

Under the null hypothesis that the intervention has no effect, it is expected that the target individual would simply continue to follow the natural age-decline trajectory consistent with that trajectory obtained from the control data. The target individual’s value at the end of a trial window of length *L*, that is at age *a*_*f*_ = *a*_*b*_ + *L*, can be modeled as a draw of a health metric value from the conditional predictive distribution with mean *ŷ*(*a*_*f*_) and predictive variance equal to the underlying posterior variance plus the residual variance associated with a phenotype value at a single future visit:

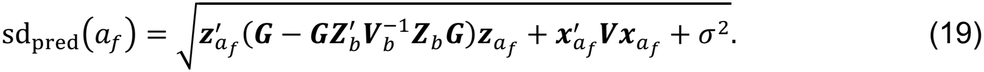

The probability of reaching the age-reversed target phenotype values (i.e., the THS) can then be computed from the upper tail of the relevant probability distribution using *y*_target_ and sd_pred_:

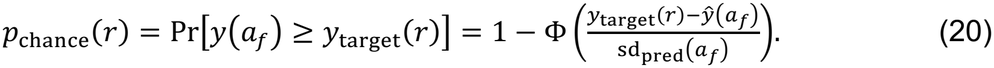

The variation exploited in equation 20 reflects the variation in control aging trajectories: sd_pred_ is built from the random slope spread, i.e., how much the individual trajectories spread out, together with residual noise. The further back one reverses, the higher and less probable the target, so that if the individual attains it while on the intervention it is not likely to occur by chance.

Equation 20 treats *y*_target_(*r*) as a fixed, prespecified threshold, which is exactly what it is in a trial; in fact, since it is computed before follow-up it could be written into a trial protocol as a THS. If instead one wishes to propagate the estimation uncertainty in the threshold itself, the relevant quantity is the distribution of the difference *D* = *y*(*a*_*f*_) – *y*_target_(*r*), whose variance accounts for the fact that both predictions are built from the same baseline health metric value(s) and are therefore positively correlated:

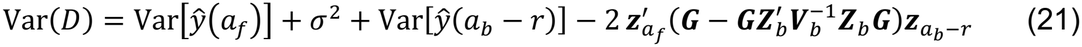

We consider treating both *y*_target_ fixed and explore the properties of equation 20 in simulation studies in the next section. Application of equation 20 and 21 would yield very different values in a setting involving very large reversals, where an estimated THS’s own standard deviation will be largest, and use of equation 21 rather than equation 20 which is the more conservative of the two.

### 3.5. Deriving the years reversed from observed follow-up values

An observed on-intervention follow-up value *y*_obs_ can be converted into interpretable years of reversal by dividing the value gained by the target individual’s own rate of decline; i.e., by their Best Linear Unbiased Prediction (BLUP) slope 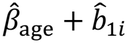:

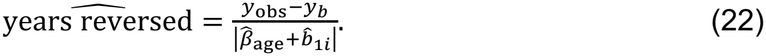

Equation 22 counts the number of years the THS value is younger than the person’s own THS at their age at baseline. Adding the expected decline over the follow-up window gives years reversed versus what is expected from aging based on the controls:

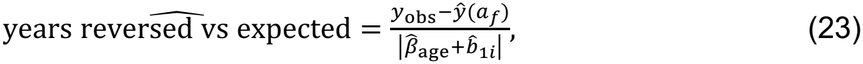

which is the larger of the two and is the quantity that corresponds to the counterfactual comparison for gauging the significance of an observed follow-up health metric value post-intervention. Individuals with several longitudinal visits, which make the estimate of a target individual’s slope more reliable, yield tighter predictions and sharper reversal estimates. Note that if the denominator in equations 22 and 23 is near zero, equations 22 and 23 are unstable and can be arbitrarily large, so their use should require bounds on the estimates or use the population slope as the denominator when the personal slope is near 0.0.

## RESULTS AND APPLICATIONS

We used simulation studies to showcase the methodology described in sections 1-3 of the METHODS section. These simulations had common elements including: 1. a longitudinal control population generated from known parameters based on equations 1-4, with unequal numbers of visits per subject and non-uniform visit timing; 2. a mixed model fit to those simulated data; 3. a comparison of the estimated parameters and those used to generate the data; and 4. baseline phenotype data from one or two target individuals, which were then evaluated against the model-reconstructed baseline to follow-up change distribution. R was used to conduct the simulations (code available upon request)(21, 22). Figures 2-4 display the simulated control trajectories in a neutral background color with the target individual’s baseline and follow-up values in darker foreground colors. We emphasize that these simulations are to showcase the calculations, not explore the empirical properties nor robustness of the models and constructs provided in equations 1-23.

**Figure 2.**
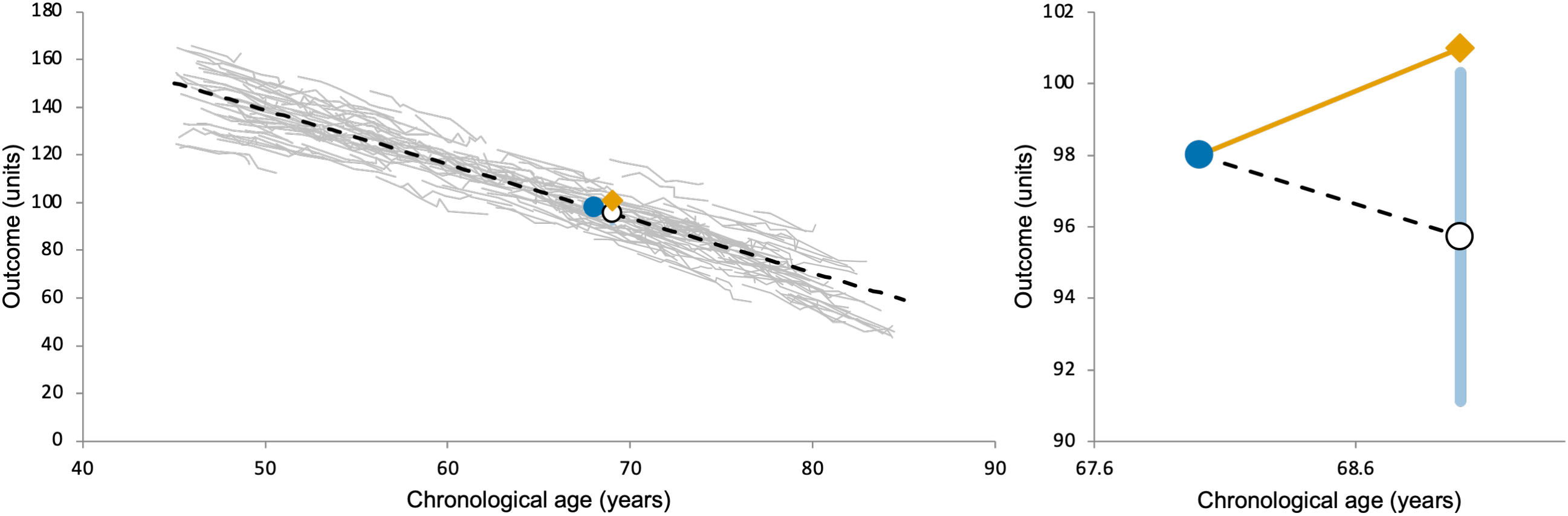
Simulated setting involving a linear decline in a health metric and THS. Left panel: simulated control trajectories from age 45-85 (gray) with the target individual’s baseline value of 98 at age 68 (blue dot) and observed follow-up value 101 one-year later (yellow dot) despite an expected natural decline (white dot). Right panel: one year change based on the simulated data in the left panel. The blue dot is the baseline value at age 68 and the yellow diamond is the observed value 1 year later. The white dot is the value the target individual was expected to exhibit based on the control data (gray trajectories in the left panel) and the blue vertical line is the standard error of the expected change.

### Linear Models

A simulated control population of 220 individuals with a total of 1219 observations, with 3 to 8 visits per individual occurring at non-uniform times over a six-year window with baseline ages of the individuals spread from 45 to 85 years. The phenotype declined linearly with a population slope of -2.30 units per year, with a simple covariate and random intercept, random slope and residual noise effects. The fitted model was consistent with model in equations 1-4 with y ∼ t * age_c and a random intercept and slope in time per subject. The generated and estimated (in parentheses) values were: Intercept beta_0 = 105 (104.67); Age effect beta_a = -2.3 (-2.27); covariate effect = 0.4 (0.35); SD random intercept = 7.0 (6.75); SD random slope = 0.35 (0.35); and residual standard deviation (sigma) = 1.6 (1.63). The estimates are consistent with the generative values, including the two quantities that the threshold depends on most: the random-slope standard deviation and the residual standard deviation.

A target individual was simulated with age 68 at baseline and a baseline phenotype value of 98 and was re-measured a year later and exhibited a health metric value of 101 reflecting an observed change of 3.0 units against an expected change of -2.27 units assuming an expected age-related decline. Relevant statistics for this target individual using equations 1-9 are: Baseline age (yr) = 68; Baseline phenotype value = 98; Gap Delta-t (yr) = 1; Observed follow-up phenotype value = 101; Observed change = 3; Expected change under a natural decline based on control data = -2.27; Individual-referenced standard deviation (sd_pop) = 2.34; standard error of the mean change (se_mean) = 0.034; Predictive standard deviation (sd_pred) = 2.34; 95% reference interval for change = (-6.86.4, 2.31); z statistic = 2.25; and two-sided p-value = 0.024.

The individual-referenced component — random-slope spread over three years plus two measurement errors — is 2.34 units, whereas the uncertainty in the estimated mean change contributes only 0.034 units. These two added is 2.34 units, essentially unchanged from the individual component alone, so the width of the threshold here is set almost entirely by between-person trajectory variation and measurement error rather than by how precisely the control model was estimated. This is important as a control sample of 220 subjects is more than adequate for locating the center of the change distribution and enlarging it further would barely narrow the individual reference interval. Figure 2 depicts the results of this simulation with the shaded control trajectories having appreciable width at age 68. That is correct and not an artifact: the quantity being bounded is a change between two measured values, and even at an arbitrarily short gap the change inherits two independent measurement errors, giving the band a floor of √2 *σ*≈ 2.3 units. Only the trajectory-spread contribution grows with the gap. The resulting test statistic is z=2.25 (p=0.024), suggesting the observed health metric change of 3.0 units is improbable and thus reflects a deviation from what is expected purely by chance.

### Non-Linear Models

A control population of 250 subjects was simulated with a quadratic mean trajectory, a linear coefficient of -2.40 and a curvature coefficient of -0.04 units per year squared, so that the decline accelerates with time, together with random intercept, slope and curvature. The model in Section 3 with y ∼ t + I(t^2) was fit assuming both the fixed and random effects. The generated (and fit) parameters were: Intercept beta_0 = 105.0 (105.31); Linear beta_1 = -2.40 (-2.49); Quadratic beta_2 = -0.04 (-0.04); SD random intercept = 7.0 (7.55); SD random linear = 0.3 (0.36); SD random quadratic = 0.04 (0.037); Residual SD sigma = 1.6 (1.56). A simulated target individual was evaluated one year after the baseline observations at age 68. The target individual’s baseline value is 96 and per the natural decline based on the control data this individual is expected to exhibit a value of 93.28 one year later. However, the observed health metric value at one year follow up was 101.0 (a positive change of 5.0 units) with a predictive standard error of 2.23 units, producing a z-score of 3.46 (p<0.001). Figure 3 provides a graphical summary of the results. We explored the use of a linear approximation in this setting to see how consequential it was. The evaluation of equations 10-14 in this setting with a misspecified linear model (data not shown) resulted in a z-test statistic of 3.00 (p-<0.001). Thus, fitting a misspecified linear model to the same curved data under states the significance of the change.

**Figure 3.**
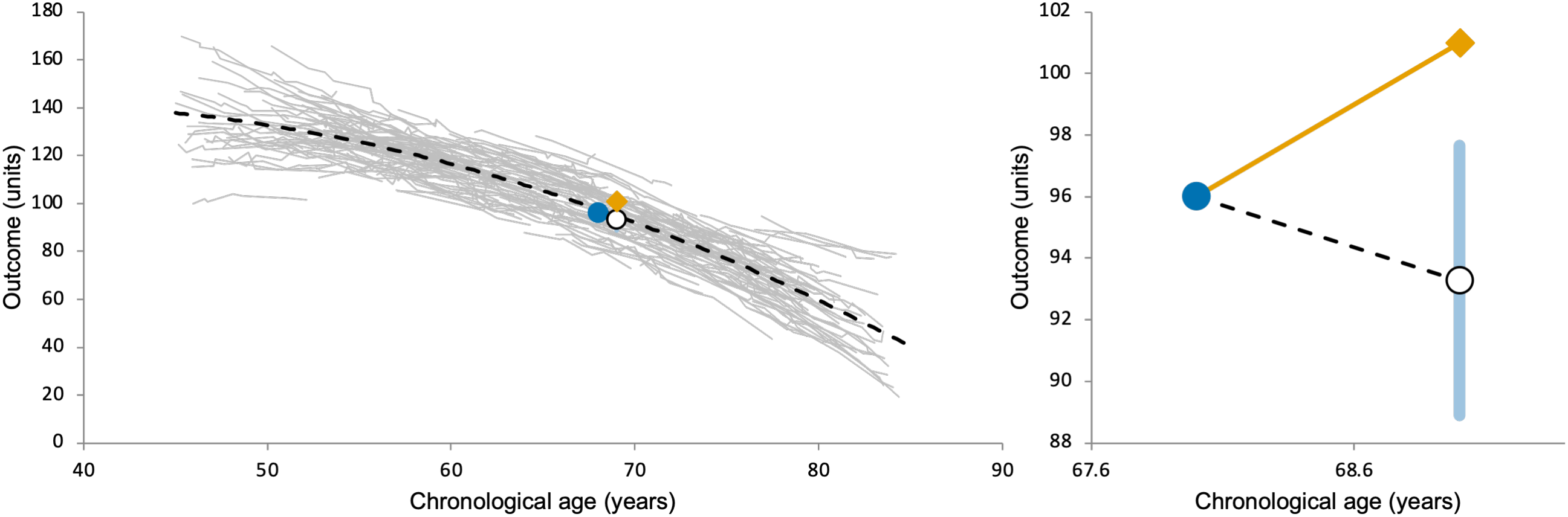
Simulated setting involving a non-linear decline in a health metric and THS. Left panel: simulated control trajectories from age 45-85 (gray) with the target individual’s baseline value of 98 at age 68 (blue dot) and observed follow-up value 103 one-year later (yellow dot) despite an expected natural decline (white dot). Right panel: one year change based on the simulated data in the left panel. The blue dot is the baseline value at age 68 and the yellow diamond is the observed value 1 year later. The white dot is the value the target individual was expected to exhibit based on the control data (gray trajectories in the left panel) and the blue vertical line is the standard error of the expected change.

### Age-Reversal THS

A control population of 200 individuals was simulated using chronological age from age 45 to 85, with 3 to 8 visits each, an age slope of -0.85 units per year, a simple covariate, and random intercepts and age slopes. The deliberately wide assumed age span for the simulations accommodates large reversal targets; e.g., 20 years back from age 68 (i.e., 48) which is still inside the range of the observed data, so that the back-prediction involves interpolation rather than extrapolation. The generating (estimated) parameters were: Intercept beta_0 (value at age 65) = 95.0 (95.59); Age slope beta_age = -0.85 (-0.761); Covariate beta_x = 1.0 (0.53); SD random intercept = 8.0 (8.11); SD random slope = 0.3 (0.33); Residual SD sigma = 4.0 (3.87). The random age-slope standard deviation is estimated at 0.32 against a true 0.30, a very mild upward bias but with potential practical consequences in this setting since this parameter controls how much individual trajectories fan out, and therefore both how far a back-prediction can plausibly reach and how wide the predictive distribution is. Overestimating it makes the chance probabilities in this study conservative. We simulated a target individual with a baseline value at age 68 of 90. This target individual is expected to exhibit a value of 89.73 one year later, but if they were to exhibit values consistent with what individuals like them exhibit 5 years earlier, they would exhibit a value of 94.40 +/-3.81; 10 years earlier 98.29+/-4.66; and 20 years earlier 106.67 +/-7.21. These values provide THS for the individual in question. Figure 4 displays the results in this setting where the target individual’s back-predicted (BLUP) THS values for 5-, 10-and 20-year reversals are provided in orange.

**Figure 4.**
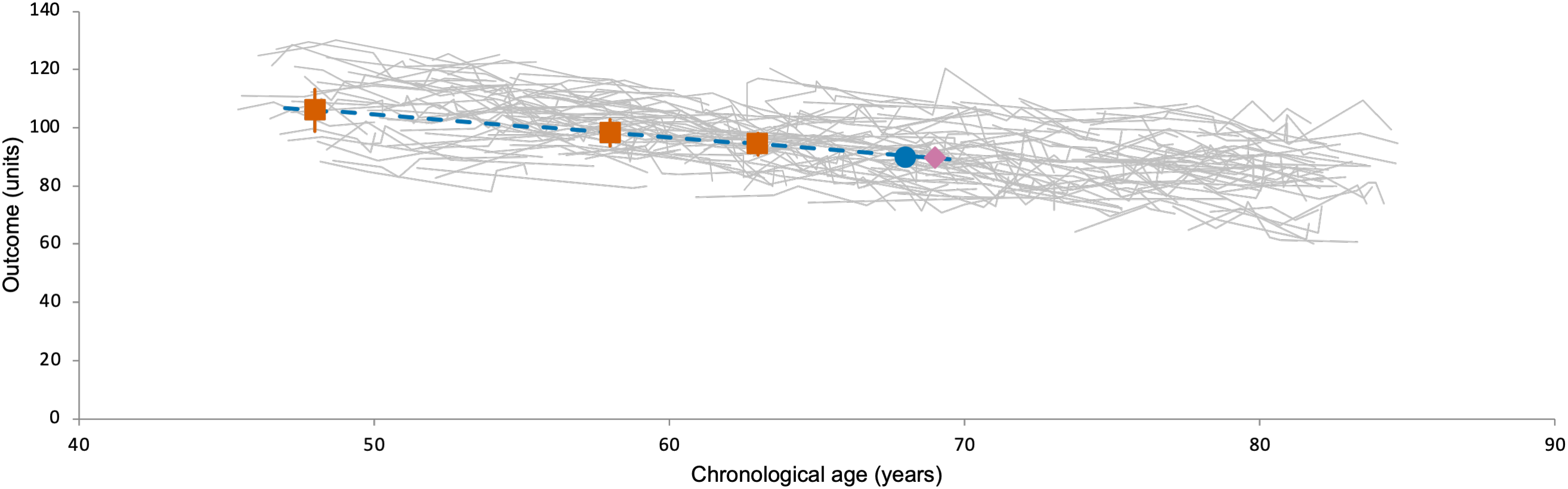
Simulated age-reversal THS. A target individual’s baseline value at age 68 was 91 (blue dot) and expected value at one-year of 89 (red diamond) and back-predicted by BLUP trajectory analysis. THS values at 5, 10 and 20 years before baseline are provided by the orange squares; with horizontal lines reflecting plus or minus one predictive standard deviation.

To explore the creation of age-reversal THS more broadly, a target individual aged 68 was evaluated under two baseline designs: one assuming a single baseline visit, and one assuming three annual pre-intervention visits, for reversal amounts of 5, 10 and 20 years with a trial window of 1 year. Table 2 provides the results. Reading down the single-visit rows, the target value rises with the reversal amount, from 94.40 units at 5 years to 106.67 units at 20 years, while the probability of naturally reaching it within the one-year window falls from 0.19 to 0.053 to 0.001. A five-year reversal is thus a weak criterion in this population: better than one participant in five would meet it by natural variation alone. A ten-year reversal is near the conventional 0.05 boundary, and a twenty-year reversal is stringent. The standard deviation attached to each target also grows with depth, from 3.81 to 7.21 units, because back-prediction over a longer interval leans more heavily on the individual’s imperfectly known personal slope. Adding two pre-intervention visits reduces the target standard deviation at a ten-year reversal from 3.60 to 2.79 units and reduces the chance probability from 0.079 to 0.058. The explanation is easily seen from Equation 17b: additional baseline observations shrink the posterior covariance of the individual’s random effects, tightening both the threshold and the natural forward prediction against which it is compared.

**Table 2.** Example age-reversal target health states (THS), required gains, and chance probabilities under two baseline designs.

| **Design** | **Reversal (yr)** | **Target age (yr)** | **Target value** | **Target SD** | **Natural 1-yr value** | **Gain required** | **p (chance)** | **p (threshold uncertainty)** |
|---|---|---|---|---|---|---|---|---|
| 1 visit | 5 | 63 | 94.4 | 3.81 | 89.73 | 4.51 | 0.188 | 0.146 |
| 1 visit | 10 | 58 | 98.3 | 4.66 | 89.73 | 8.41 | 0.053 | 0.055 |
| 1 visit | 20 | 48 | 106.1 | 7,21 | 89.73 | 16.19 | <0.001 | 0.019 |
| 3 visits | 5 | 63 | 92.3 | 2.56 | 87.78 | 2.37 | 0.162 | 0.156 |
| 3 visits | 10 | 58 | 95.9 | 3.63 | 87.78 | 6.10 | 0.035 | 0.062 |
| 3 visits | 20 | 48 | 103.4 | 6.51 | 87.78 | 13.55 | <0.001 | 0.024 |

The final column in Table 2 applies Equation 21, propagating the estimation uncertainty in the threshold itself rather than treating it as a fixed prespecified value. The two columns agree closely at shallow reversals but diverge at depth: at a twenty-year reversal from a single baseline visit the probability moves from <0.001 to 0.019. These address different questions, however. In a trial where the threshold is computed from pre-intervention data and written into the protocol, the prespecified-threshold column is the appropriate one; the threshold-uncertainty column is the more conservative and is the appropriate sensitivity analysis, and the gap between them is a direct measure of how much of the apparent stringency of a deep reversal target rests on the precision of the back-prediction.

## DISCUSSION

The proposed methodology is meant to address questions about not only the meaningfulness of clinical trial endpoints, but also how to contextualize potential responses probabilistically for any one individual, both prior to the initiation of a trial as well as after intervention data have been collected. The methodology is also very flexible in many ways, as it can form the basis for other types of analyses. For example, it can be used to assess the probability of values associated with any THS, not just those based on age-reversals of some sort. In addition, the methodology can also be used to design equivalence trial endpoints. Thus, if there is a desire to show that one intervention performs just as well (i.e., equivalently) to another comparator intervention, then target values associated with responses to the comparator intervention could define THS for a study of the novel intervention. Also, the methodology can be extended to consider multivariate outcomes (Schork, manuscript in preparation) as well as used in sequential clinical trials (REFS; Schork, manuscript in preparation).

It is arguable that some of the motivation for, and properties of, THS-based trials are restrictive. For example, if an intervention, even on average, significantly changes a health metric of interest relative to controls, then that speaks to the ability of the intervention to modulate its target and affect the health metric of interest. More restrictive and conservative criteria associated with a THS could be too restrictive in making claims about the intervention’s effects and its potential for exploring the intervention and perhaps improving it. However, one should ask whether it is appropriate to motivate or ground clinical trials testing the efficacy of an intervention on anything but the bona fide benefit to the participating living human beings. Proof-of-concept and early Phase I and II studies exploring, e.g., target engagement, dosing, and toxicities have a role to play, and any evidence for an effect, clinically meaningful or not, reflects the potential of the intervention. In addition, one can always perform post-hoc analyses on data comparing baseline and achieved values to gauge the statistical significance of the differences between a control arm or synthetic control data irrespective of the use of THS criteria. Also, it may be that important covariates have been ignored in the derivation of THS values for any individual (e.g., they changed their behaviors prior to the initiation of the trial that belie their past behaviors and what value they would have likely exhibited in the past). However, not only can covariate information be incorporated into analyses generating synthetic controls and probabilistic THS and related constructs, but missing covariates are a problem for the analysis and interpretation of any clinical trial, not just those involving THS.

There are a few overt limitations of the proposed model as described. First, linearity of an age trajectory may be unrealistic for most phenotypes of interest so the non-linear models, which are more complicated to work with and estimate, deserve more attention. Second, for the age-reversal based THS calculations it may be problematic to extrapolate beyond the times and age captured in the control data set. Thus, a 20-year reversal for someone entering into a trial at age 68 requires the model to predict a value for that individual at age 48. If the control cohort started recruitment with individuals 60 years or older, the resulting THS value would require an extrapolation that could be problematic. The simulations discussed in the Results section focusing on age-reversal THS deliberately use a control population spanning ages 45 to 85 so that the deepest reversal examined remains inside the observed range. Third, a single baseline measurement leaves the individuals’ slope estimates highly variable depending on how large the measurement error is. Predictions then shrink heavily toward the population slope, so pre-intervention repeated measurements could strengthen appropriate inferences. Fourth, the use of multiple age-reversal THSs for any individual may require multiple comparisons corrections, especially if many reversal THS values or many individuals are screened. Fifth, importantly, a small *p*_chance_ reflects improbability of trajectories and changes under conditions without an intervention (e.g., natural aging trajectories) but may not be sufficient for making causal connections between the intervention and the changes. The use of a contemporaneous control arm for the study, or the use of a target individual’s own pre-intervention trajectory, are best for making causal claims. Sixth, the data set used to generate synthetic control trajectories to establish THS response probabilities must be unbiased with sufficiently accurate measures to be reliable. Despite these issues, the proposed use of THS and the statistical constructs surrounding them, could usher in a new generation of clinical trials designs appropriate for testing health interventions of all types, including geroprotectors.

## Data Availability

All data produced in the present work are simulated and are contained in the manuscript.

## Data Availability

All data produced in the present work are simulated and are contained in the manuscript.

## ACKNOWLEDGEMENTS

NJS is supported in part by NIH grants: 1U19AG023122-16; UH3 AG064706; and U19 AG065169 and UH3 AG064706-05S1; and U19 AG065169. The authors would like to thank the nonprofit 501c(3) XPRIZE Foundation for support of the clinical trials and competition; XPRIZE Healthspan receives support from Co-Title Sponsors Hevolution Foundation and Chip Wilson / SOLVE FSHD, in addition to contributions from benefactors including Christian Angermayer, Carl B. Barney, the Blundy Family, Kas Bordier, Peter H. Diamandis, Charlie and Lorie Epstein, the Eleanor and Howard Morgan Family Foundation, Dana and Rob Hamwee, Daniel Krizek, Nancy and Howard Marks, Chris Ouwinga, Christian Peneff, SeneGence, Mark S. Siegel, Todd and Karen Wanek, Sergey Young, and an anonymous donor.

## REFERENCES

1. McGlothlin AE, Lewis RJ. Minimal clinically important difference: defining what really matters to patients. JAMA. 2014;312(13):1342–3. Epub 2014/10/01. doi: 10.1001/jama.2014.13128. PubMed PMID: 25268441.

2. Terluin B, Eekhout I, Terwee CB, de Vet HC. Minimal important change (MIC) based on a predictive modeling approach was more precise than MIC based on ROC analysis. J Clin Epidemiol. 2015;68(12):1388–96. Epub 2015/04/29. doi: 10.1016/j.jclinepi.2015.03.015. PubMed PMID: 25913670.

3. Kraemer HC, Kupfer DJ. Size of treatment effects and their importance to clinical research and practice. Biol Psychiatry. 2006;59(11):990–6. Epub 2005/12/22. doi: 10.1016/j.biopsych.2005.09.014. PubMed PMID: 16368078.

4. Bulovic I, Wunnava S, Yoon W, Dunn AG, Miller T, Bourgeois FT. Monitoring Changes in Clinical Trial Primary Outcomes Using Large Language Models. JAMA Netw Open. 2026;9(9):e2634214. Epub 2026/09/16. doi: 10.1001/jamanetworkopen.2026.34214. PubMed PMID: 42747855; PubMed Central PMCID: PMCPMC13583659.

5. Rothwell JC, Julious SA, Cooper CL. A study of target effect sizes in randomised controlled trials published in the Health Technology Assessment journal. Trials. 2018;19(1):544. Epub 2018/10/12. doi: 10.1186/s13063-018-2886-y. PubMed PMID: 30305146; PubMed Central PMCID: PMCPMC6180439.

6. Glaros AG. Statistical significance, clinical importance and effect sizes: Enhancing understanding of a study’s results. J Oral Rehabil. 2025;52(8):1185–92. Epub 2024/07/03. doi: 10.1111/joor.13759. PubMed PMID: 38956893.

7. Kritchevsky S, Zamora E, Bhasin S, Cohen A, Chandler A, Covinsky K, et al. Selecting Appropriate Clinical Trial Endpoints for Geroscience Trials: A Path Towards Consensus. Res Sq. 2025. Epub 2025/02/24. doi: 10.21203/rs.3.rs-5920485/v1. PubMed PMID: 39989956; PubMed Central PMCID: PMCPMC11844647.

8. Cummings SR, Kritchevsky SB. Endpoints for geroscience clinical trials: health outcomes, biomarkers, and biologic age. Geroscience. 2022;44(6):2925–31. Epub 2022/10/20. doi: 10.1007/s11357-022-00671-8. PubMed PMID: 36260264; PubMed Central PMCID: PMCPMC9768060.

9. Schork NJ, Beaulieu-Jones B, Liang W, Smalley S, Goetz LH. Does Modulation of an Epigenetic Clock Define a Geroprotector? Advances in Geriatric Medicine and Research. 2022;4(1). Epub 2022/04/26. doi: 10.20900/agmr20220002. PubMed PMID: 35466328; PubMed Central PMCID: PMCPMC9022671.

10. Justice JN. XPRIZE Healthspan is a global competition to restore function. Nat Aging. 2024;4(2):165–6. Epub 2024/01/23. doi: 10.1038/s43587-024-00569-4. PubMed PMID: 38253892.

11. Cipriano A, Justice J, Poganik JR, Moqri M, Abudayyeh OO, Gootenberg J, et al. Immune aging biomarkers for clinical trials. Nat Med. 2026;32(7):2368–82. Epub 2026/07/04. doi: 10.1038/s41591-026-04493-5. PubMed PMID: 42399672.

12. Letnes JM, Dalen H, Aspenes ST, Salvesen O, Wisloff U, Nes BM. Age-related change in peak oxygen uptake and change of cardiovascular risk factors. The HUNT Study. Prog Cardiovasc Dis. 2020;63(6):730–7. Epub 2020/09/25. doi: 10.1016/j.pcad.2020.09.002. PubMed PMID: 32971113.

13. Thorlund K, Dron L, Park JJH, Mills EJ. Synthetic and External Controls in Clinical Trials - A Primer for Researchers. Clin Epidemiol. 2020;12:457–67. Epub 2020/05/23. doi: 10.2147/CLEP.S242097. PubMed PMID: 32440224; PubMed Central PMCID: PMCPMC7218288.

14. Bouttell J, Craig P, Lewsey J, Robinson M, Popham F. Synthetic control methodology as a tool for evaluating population-level health interventions. J Epidemiol Community Health. 2018;72(8):673–8. Epub 2018/04/15. doi: 10.1136/jech-2017-210106. PubMed PMID: 29653993; PubMed Central PMCID: PMCPMC6204967.

15. Soumma S, Arefeen A, Carpenter S, M H, Ghasemzadeh H. Counterfactual Modeling with Fine-Tuned LLMs for Health Intervention Design and Sensor Data Augmentation. EEE Open Journal of Engineering in Medicine and Biology. 2026;7:232–40. doi: 10.1109/OJEMB.2026.3697994.

16. Lukas LP, Hakansson S, Tuci M, Torres-Espin A, Rupp R, Taran O, et al. Exploring synthetic controls in rare diseases with a proof of concept in spinal cord injury. BMC Med. 2025;23(1):581. Epub 2025/10/25. doi: 10.1186/s12916-025-04405-3. PubMed PMID: 41137105; PubMed Central PMCID: PMCPMC12551237.

17. Wu CY, Chen L, Dickson JR, Zhang B, Arnold SE, Dodge HH. Synthetic control methods for n-of-1 and parallel-group trials in Alzheimer’s disease: A proof-of-concept study using the I-CONECT. Alzheimers Dement. 2025;21(7):e70460. Epub 2025/07/07. doi: 10.1002/alz.70460. PubMed PMID: 40621876; PubMed Central PMCID: PMCPMC12230867.

18. Crawford JR, Garthwaite PH, Howell DC, Venneri A. Intra-individual measures of association in neuropsychology: inferential methods for comparing a single case with a control or normative sample. J Int Neuropsychol Soc. 2003;9(7):989–1000. Epub 2004/01/24. doi: 10.1017/S1355617703970032. PubMed PMID: 14738281.

19. Crawford JR, Garthwaite PH. Statistical methods for single-case studies in neuropsychology: comparing the slope of a patient’s regression line with those of a control sample. Cortex. 2004;40(3):533–48. Epub 2004/07/21. doi: 10.1016/s0010-9452(08)70145-x. PubMed PMID: 15259332.

20. Satterthwaite FE. An approximate distribution of estimates of variance components. Biometrics. 1946;2(6):110–4. Epub 1946/12/01. PubMed PMID: 20287815.

21. Pinheiro J, Bates D. Mixed-Effects Models in S and S-PLUS. New York: Springer; 2000.

22. R_Core_Team. R: A Language and Environment for Statistical Computing. Computing RFfS, editor. Vienna, Austria: R FOundation for Statistical Computing; 2025.

23. Ruilope LM, Salvetti A, Jamerson K, Hansson L, Warnold I, Wedel H, et al. Renal function and intensive lowering of blood pressure in hypertensive participants of the hypertension optimal treatment (HOT) study. J Am Soc Nephrol. 2001;12(2):218–25. Epub 2001/02/07. doi: 10.1681/ASN.V122218. PubMed PMID: 11158211.

24. Nuki G, Bresnihan B, Bear MB, McCabe D, European Group Of Clinical I. Long-term safety and maintenance of clinical improvement following treatment with anakinra (recombinant human interleukin-1 receptor antagonist) in patients with rheumatoid arthritis: extension phase of a randomized, double-blind, placebo-controlled trial. Arthritis Rheum. 2002;46(11):2838–46. Epub 2002/11/13. doi: 10.1002/art.10578. PubMed PMID: 12428223.

25. Vidt DG. The ALLHAT Trial. Diuretics are still the preferred initial drugs for high blood pressure. Cleve Clin J Med. 2003;70(3):263–9. Epub 2003/04/08. doi: 10.3949/ccjm.70.3.263. PubMed PMID: 12678218.

26. McKenney JM, Jones PH, Adamczyk MA, Cain VA, Bryzinski BS, Blasetto JW, et al. Comparison of the efficacy of rosuvastatin versus atorvastatin, simvastatin, and pravastatin in achieving lipid goals: results from the STELLAR trial. Curr Med Res Opin. 2003;19(8):689–98. Epub 2003/12/23. doi: 10.1185/030079903125002405. PubMed PMID: 14687438.

27. Rutgeerts P, Sandborn WJ, Feagan BG, Reinisch W, Olson A, Johanns J, et al. Infliximab for induction and maintenance therapy for ulcerative colitis. N Engl J Med. 2005;353(23):2462–76. Epub 2005/12/13. doi: 10.1056/NEJMoa050516. PubMed PMID: 16339095.

28. Tashkin DP, Rennard S, Hays JT, Ma W, Lawrence D, Lee TC. Effects of varenicline on smoking cessation in patients with mild to moderate COPD: a randomized controlled trial. Chest. 2011;139(3):591–9. Epub 2010/09/25. doi: 10.1378/chest.10-0865. PubMed PMID: 20864613.

29. Langley RG, Elewski BE, Lebwohl M, Reich K, Griffiths CE, Papp K, et al. Secukinumab in plaque psoriasis--results of two phase 3 trials. N Engl J Med. 2014;371(4):326–38. Epub 2014/07/10. doi: 10.1056/NEJMoa1314258. PubMed PMID: 25007392.

30. Robinson JG, Farnier M, Krempf M, Bergeron J, Luc G, Averna M, et al. Efficacy and safety of alirocumab in reducing lipids and cardiovascular events. N Engl J Med. 2015;372(16):1489–99. Epub 2015/03/17. doi: 10.1056/NEJMoa1501031. PubMed PMID: 25773378.

31. Goadsby PJ, Reuter U, Hallstrom Y, Broessner G, Bonner JH, Zhang F, et al. A Controlled Trial of Erenumab for Episodic Migraine. N Engl J Med. 2017;377(22):2123–32. Epub 2017/11/25. doi: 10.1056/NEJMoa1705848. PubMed PMID: 29171821.

32. Wilding JPH, Batterham RL, Calanna S, Davies M, Van Gaal LF, Lingvay I, et al. Once-Weekly Semaglutide in Adults with Overweight or Obesity. N Engl J Med. 2021;384(11):989–1002. Epub 2021/02/11. doi: 10.1056/NEJMoa2032183. PubMed PMID: 33567185.

